# EMULATE: an evidence-grounded, human-in-the-loop tool for designing, auditing, and executing target trial emulation protocols

**DOI:** 10.64898/2026.11.28.26369192

**Authors:** Hao Dai, Xing He, Tien-Yu Chang, Yuhang Jiang, Jiale Zhang, Hongyu Chen, Yao An Lee, Rotana M Radwan, Yi Zheng, Jingchuan Guo, Jiang Bian

## Abstract

**Background:** Studies of similar real-world evidence (RWE) questions often reach conflicting conclusions, partly because of how their protocols are designed. A complete target trial emulation (TTE) protocol requires many interdependent decisions, and errors in eligibility, time zero, or treatment assignment introduce avoidable bias. Few tools support investigators while they design such protocols.

**Objective:** To develop and evaluate EMULATE, a tool that helps investigators turn a clinical question into a complete, bias-audited, and executable TTE protocol.

**Methods:** EMULATE is a locally run, human-in-the-loop tool in which large language model (LLM) agents propose options for each protocol decision from a citation-linked knowledge graph of published TTE studies; the investigator makes every decision. The tool audits the protocol against a 19-rule bias rulebook, data model feasibility rules, and the TARGET checklist, then compiles it into an analysis that runs on local data and returns only aggregate results. We re-specified a published analysis of glucagon-like peptide-1 receptor agonists (GLP-1 RA) and cancer in adults with obesity and executed it in a multi-site electronic health record network, tested the audit on 20 GLP-1 RA protocols (15 seeded with one known flaw), and assessed the defensibility of 575 options proposed for four GLP-1 RA questions.

**Results:** The protocol specified with EMULATE met all 32 applicable TARGET items and, executed in the Indiana Network for Patient Care, yielded a hazard ratio for overall cancer of 0.82 (95% CI, 0.76–0.90), similar to the published OneFlorida+ estimate (0.83; 0.76–0.91). The audit detected 8 of 9 flaws in three structural categories (immortal time, selection at time zero, prevalent-user bias) without false positives, but none of 6 flaws requiring clinical knowledge (positivity, confounding by indication). An LLM judge rated 91.3% of options defensible; a 20-option human audit (κ = 0.80) found the judge lenient.

**Conclusions:** EMULATE supported TTE protocol design by grounding decisions in published precedent, flagging structural flaws before analysis, and compiling protocols into executable analyses. It missed flaws that require clinical knowledge, and the evaluations were small and limited to GLP-1 RA questions. It addresses protocol completeness and auditability, not the validity of causal estimates.

## 1. Introduction

Real-world evidence (RWE) is evidence about the effects of medical interventions derived from data collected during routine care, such as electronic health records, administrative claims, and registries. It now informs decisions once reserved for randomized trials: regulators use it to support new indications and post-marketing safety assessments, payers to decide coverage, and guideline panels to fill gaps where trials are absent, infeasible, or too slow. ^1–4^ Yet studies that pose the *same* clinical question with comparable data often reach different answers. ^5,6^

The debate over glucagon-like peptide-1 receptor agonists (GLP-1 RA) and cancer illustrates the problem. Target trial emulation (TTE) studies comparing GLP-1 RA with sodium-glucose cotransporter-2 inhibitors (SGLT2i) in type 2 diabetes disagree even on a single outcome. One reports a *lower* incidence of renal-cell and urothelial carcinoma with SGLT2i than with GLP-1 RA, ^7^ whereas a summary of other work reports *similar* kidney-cancer risk for the two classes. ^8^ Other GLP-1 RA emulations reach different conclusions for pancreatic cancer^9^ and for overall cancer in obesity. ^10^ Each is a defensible analysis, yet together they do not cohere, and it is hard to explain why when the design choices behind each estimate are not reported in comparable form. Because these studies also differ in data source, population (type 2 diabetes vs obesity), and comparator, we cite them to show that defensible studies disagree, not to claim that protocol differences alone explain the divergence.

Such disagreement is usually attributed to data heterogeneity: different databases capture different patients, coding practices, and care contexts. That explanation is real but incomplete. Variation in RWE findings has at least four sources: the data source; the population and care context it represents; the study protocol, that is, how the question is translated into eligibility criteria, time zero, treatment strategies, comparator, outcome, follow-up, and confounding adjustment; and the analytic implementation, that is, how a fixed protocol is coded. The field has invested heavily in the first two, through common data models and federated analytics that harmonize data structure and allow analysis without moving patient-level data. ^11–16^ The protocol and its implementation, by contrast, are the sources most directly under investigators’ control, and they matter. A single question admits many defensible protocols, each exposed to well-known failure modes such as immortal time, prevalent-user, and time-zero selection bias. ^6,17–19^ When a design is described only in free text, independent teams also implement it differently, enough to change cohort composition and, in some studies, effect estimates. ^20,21^

Good protocol design is therefore central to credible RWE. Target trial emulation provides the causal *design grammar*, ^22^ yet published emulations often omit key elements of the target trial protocol and its emulation, ^23^ and a sound design requires many interdependent decisions, each with its own failure modes. Existing resources help only in part. Reporting standards such as TARGET, ^24^ STaRT-RWE, ^25^ and RECORD-PE^26^ specify *what to report*. Risk-of-bias tools such as ROBINS-I appraise studies *after the fact*. ^27^ Large network programs distribute executable *analytic code* over common data models, ^28^ but this presupposes a fully specified design. None of these resources supports the design step itself: choosing among defensible options in light of how earlier emulations made the same decision, checking the draft for structural bias before any data are analyzed, and turning the reviewed design into executable code without re-implementation.

To fill this gap, we developed **EMULATE** (**E**xplicit question specification, **M**ethodological knowledge base, **U**nambiguous protocol generation, **L**ocal implementation without data sharing, and **A**uditable, **T**ransparent **E**vidence generation). EMULATE is a locally run, human-in-the-loop tool that helps investigators turn a clinical question into a TTE protocol that is grounded in published precedent, audited for bias at design time, and executable on local data. For each design decision, it retrieves how published emulations made that decision and proposes a small set of cited options; the investigator selects one or specifies an alternative. EMULATE then audits the assembled protocol against a bias rulebook and the TARGET checklist and compiles it into a protocol package that runs on the investigator’s own data and returns only aggregate results. We asked three questions. Can a protocol specified with EMULATE be executed end to end on real-world data? Does the design-time audit detect known flaws? Are the options EMULATE proposes methodologically defensible? Our claims concern the design process (the completeness, explicitness, auditability, and executability of protocols), not the validity of the resulting causal estimates.

## 2. Methods

EMULATE produces a computable protocol: a target-trial-aligned study specification that records the evidence behind each decision, together with an automated assessment of its completeness and risk of bias. It works in three steps (**Figure 1**). First, it grounds each design choice in precedent retrieved from a knowledge graph of published target trial emulations, and the investigator accepts or overrides each choice. Second, it audits the assembled protocol against a bias rulebook and a reporting checklist. Third, it compiles the protocol into workflows that run on a site’s own data and return only aggregate results. EMULATE runs on the investigator’s own machine. Only the clinical question, protocol content, and literature-derived evidence are sent to a configurable large language model (LLM) provider; no patient-level data are transmitted. The subsections below describe the evidence layer (Track A), the protocol designer (Track B), the implementation pipeline (Track C), and the evaluation design.

**Figure 1.**
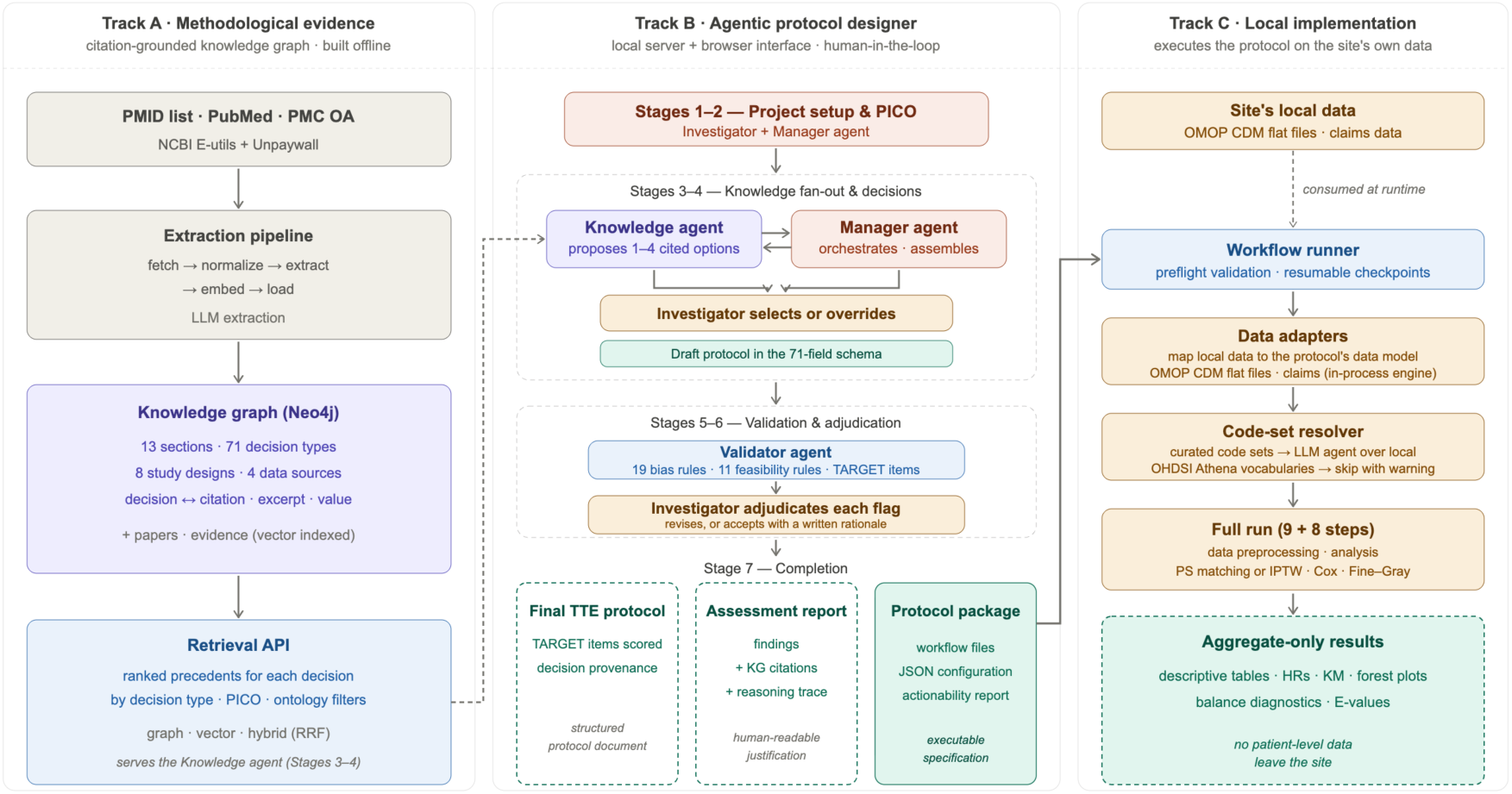
Overview of EMULATE. Track A builds and queries a citation-grounded knowledge graph of published target trial emulations. Track B is the protocol designer, organized in seven stages, in which the **investigator makes every protocol decision**. Track C compiles the final protocol and executes it on the site’s own data, returning only aggregate results. API, application programming interface; CDM, common data model; HR, hazard ratio; IPTW, inverse probability of treatment weighting; KG, knowledge graph; KM, Kaplan–Meier; LLM, large language model; NCBI, National Center for Biotechnology Information; OHDSI, Observational Health Data Sciences and Informatics; OMOP, Observational Medical Outcomes Partnership; PICO, population, intervention, comparator, outcome; PMC OA, PubMed Central Open Access subset; PMID, PubMed identifier; PS, propensity score; RRF, reciprocal rank fusion; TTE, target trial emulation.

### Track A: Methodological evidence and citation grounding

Track A supplies the evidence behind each design decision and can operate in three modes. In knowledge-graph mode, the recommended mode and the one used in all evaluations reported here, EMULATE retrieves methodological precedent from a local, citation-grounded knowledge graph (KG). Each KG record links a protocol decision to a source publication, a supporting excerpt, the value extracted from it, a confidence rating or rationale, and the design field it informs. The protocol designer queries the KG by decision type, clinical question, PICO elements, and optional ontology filters and receives ranked precedents for investigator review. Because the records are curated in advance, they can be reused across projects, updated, and audited decision by decision. In deep-research mode, an LLM agent searches and synthesizes the literature for each decision; this handles novel questions but is slow and costly, because the search is repeated for every project. In model-prior mode, the agent relies only on its pre-existing methodological knowledge; this is fast and useful for exploratory drafting, but decisions remain flagged as unsupported until citations are added or the investigator confirms them.

In every mode, the investigator remains responsible for the final decisions. EMULATE records whether each decision rests on KG evidence, deep-research citations, investigator-supplied citations, or model knowledge alone, and carries this provenance into the audit trail so that reviewers can distinguish cited decisions from unsupported ones.

### Track B: Agentic protocol designer

A local server with a browser interface runs a seven-stage workflow: (1) project setup; (2) PICO specification, which determines the decisions the question requires; (3) knowledge fan-out, in which one Knowledge agent retrieves and synthesizes evidence for each literature-based decision; (4) decision, in which the investigator selects an option or enters an override; (5) validation; (6) adjudication; and (7) completion, which produces the final protocol, the assessment report, and the protocol package.

#### Agent roles

Three agents keep evidence generation separate from decision-making. The Manager agent runs the workflow, assembles the draft, applies the investigator’s edits, and compiles the protocol, but never supplies evidence. For each decision, a Knowledge agent queries the KG and condenses the retrieved evidence into one to four mutually exclusive options, each with its own citations, ontology terms, and code mappings. It also takes earlier decisions into account to keep the protocol internally consistent. The Validator audits the assembled protocol.

#### Investigator authority and audit trail

The investigator makes every protocol decision; EMULATE proposes, checks, and documents. When the investigator overrides an option, the evidence behind the replaced option is archived. Bias flags are never corrected automatically: the investigator either revises the decision or accepts the limitation with a written rationale, which is kept in the assessment report. Every action is recorded in an append-only log, and a per-decision bibliography records which studies supported each choice.

#### Computable eligibility

At the decision stage, the selected eligibility criteria are converted into a structured, machine-readable form that the implementation pipeline uses directly (Supplementary Methods, section 2).

#### Design-time audit

The Validator runs three checks, each reviewed by the investigator. The bias check applies a rulebook of 19 literature-based rules in 8 categories: confounding, selection, information, time-related, missing data, modeling, estimand and analysis, and other (Table S1). The feasibility check applies 11 rules that flag design elements the OMOP common data model (CDM) cannot directly support. The completeness check scores the protocol against the TARGET checklist, operationalized as 41 assessable items.^24^ Each flag receives a severity rating and a reviewer note, and the investigator revises the decision or accepts the flag. Successive versions are summarized in a human-readable assessment report.

The audit operates on individual decisions. The Validator maps each protocol onto a schema of 71 decision fields in 13 sections (Table S2). ^29^ Each rule reads only the fields it names, such as the target population, comparator type, time-zero definition, eligibility criteria, and confounder set. Two rules have a keyword screen; the other 17 are decided entirely by LLM reasoning over the named fields. Two structural checks look for problems outside the rulebook: a coherence check for contradictions between decisions (for example, a new-user design without a washout window) and an eligibility check for prevalent-user entry or eligibility conditioned on post-baseline information. Rule encoding and evaluation are described in Supplementary Methods, section 3.

### Track C: Local implementation

The final protocol is compiled into a protocol package consisting of workflow files for study design, data preprocessing, and analysis; JSON configuration files for covariates, outcomes, and subgroups; and an actionability report. The actionability report flags any design element that could not be mapped automatically to executable code and scores how faithfully each section was translated. A workflow runner executes the package on local data, with checks before the run and resumable checkpoints.

The pipeline maps the protocol’s clinical concepts to code lists, builds the cohorts, extracts baseline covariates, and estimates effects. It implements new-user, active-comparator, sequential-trial, and clone-censor-weight designs, with propensity-score matching or weighting, Cox and Fine–Gray models, and E-values for unmeasured confounding (Supplementary Methods, section 4). Two data adapters are provided, one for OMOP CDM flat files and one for claims data. Outputs are aggregate only: effect estimates with confidence intervals, event counts, balance diagnostics, descriptive tables, and figures. Only part of this functionality was exercised in the present evaluation; the remaining designs and estimators are implemented but have not yet been evaluated on real-world data.

### Evaluation design

We evaluated EMULATE in three ways, all using GLP-1 RA questions. First, in an end-to-end use case, we used EMULATE to re-specify our previously published analysis of GLP-1 RA use and cancer risk in adults with obesity and executed the compiled protocol in a different electronic health record (EHR) network. This tests whether the workflow can be completed and executed, not whether the estimate is correct. Second, we tested the Validator on a benchmark of protocols with seeded design flaws. Third, we assessed whether the options proposed by the Knowledge agent are methodologically defensible.

### Validator benchmark

#### Benchmark construction

We built a benchmark of 20 protocols on GLP-1 RA and cancer. Fifteen were each seeded with one well-characterized design flaw, three in each of five categories: immortal time, selection at time zero, prevalent-user, positivity, and confounding by indication. The other five contained no flaw and served as negative controls, so the benchmark provides a reference standard for both the presence and the absence of flaws. None of the benchmark protocols was part of the corpus used to build the knowledge graph.

#### Decision entry and reference labels

A protocol author, blinded to the reference labels, entered each protocol’s decisions into the structured fields read by the Validator, following the same procedure for all 20 protocols (Supplementary Methods, section 5). A human expert wrote and revised the reference labels independently of the entered fields and of the Validator’s output.

#### Validator configuration

We ran the full Validator once on a frozen, version-tagged configuration (Supplementary Methods, section 3). For this evaluation, each rule was adjudicated by a separate LLM instance rather than by the deployed evaluator; this changes how the evidence for a rule is judged, not which fields the rule reads. Comparison with a panel of expert epidemiologists remains future work.

#### Primary and secondary categories

The Validator is designed to detect flaws visible in the protocol’s own structure, such as misalignment of time zero, eligibility, and treatment assignment. Before scoring the benchmark, we therefore prespecified the three structural categories (immortal time, selection at time zero, and prevalent-user bias) as the primary evaluation. Positivity and confounding by indication were secondary, because detecting them usually requires knowledge from outside the protocol, such as which comorbidities contraindicate a comparator or which factors drive both treatment choice and outcome. We report results for all five categories.

#### Metrics

The unit of analysis was the protocol–category pair (20 protocols × 5 categories). For each category, the 3 protocols seeded with that flaw were positives and the other 17 (5 clean controls and 12 seeded with a different flaw) were negatives. We report sensitivity, specificity, and positive predictive value (PPV) with Wilson 95% confidence intervals. Because each category has only three positives, sensitivity estimates are imprecise; scoring rules are detailed in Supplementary Methods, section 5.

### Option defensibility

#### Aim

This evaluation asks whether the options proposed by the Knowledge agent are methodologically defensible for the question, not whether the option the investigator finally selects is optimal, which remains a human judgment. For each decision, the Knowledge agent proposes one to four mutually exclusive options; we estimated the fraction that a competent TTE methodologist would consider a plausible answer for the given PICO.

#### Corpus and questions

We used a fixed snapshot of the knowledge graph, whose corpus includes 100 TTE papers on GLP-1 RA. Because the evaluation used the same corpus from which the graph was built, it describes performance only for questions the corpus covers. To avoid circularity, options were judged against the PICO and the methodological literature rather than against the graph’s own links. To define realistic questions, we counted the corpus papers on GLP-1 RA in each candidate outcome domain and kept the four domains with at least three papers: cardiovascular (CV), cancer, Alzheimer’s disease and related dementias (ADRD), and liver disease. For each domain we wrote one PICO. All four compared new users of GLP-1 RA with new users of dipeptidyl peptidase-4 inhibitors (DPP-4i), with index dates from 2018 to 2025, and differed only in population and outcome.

#### Option generation

For each PICO, the Manager agent ran the knowledge fan-out for every planned decision, with retrieval capped at ten papers per decision. No option was preselected, so we graded the full option list rather than a default choice. The four PICOs yielded 159 decisions (cancer 71, CV 38, liver 26, ADRD 24) and 575 distinct options (mean, 3.6 per decision).

#### LLM-judge labels

Because expert labeling of all 575 options would have been costly, we labeled them with an LLM judge and audited the judge against human review. The judge (Claude Sonnet 4) saw the PICO, the decision, and one option’s summary, rationale, and citations. It labeled an option defensible if a competent methodologist would consider it a plausible answer worth presenting, even if not the best one. It labeled an option not defensible if it was off-topic, contradicted the PICO, applied a method inappropriate to the question, or was too generic to act on. The Knowledge agents ran on Claude Haiku 4.5. The judge labels are our primary labels; the human audit below estimates their bias.

#### Human audit of the judge

Because an automated judge can be systematically biased, one investigator (hereafter, the reviewer) independently relabeled a stratified random sample of 20 options (five per domain, including options the judge had labeled defensible and not defensible). We report raw agreement and Cohen’s κ, interpreted on the Landis–Koch scale. ^30^

#### Metrics

We treated each decision’s option list, in the order the tool produced it, as a ranked result. We computed precision at 4 (P@4, the fraction of options that were defensible), mean average precision (mAP@4), and normalized discounted cumulative gain (NDCG@4). The last two metrics also penalize lists that rank an indefensible option above a defensible one. Four is the maximum number of options per decision. We report metrics by domain and by decision type (definitions in Supplementary Methods, section 7).

## 3. Results

### End-to-end use case yields an estimate concordant with a published analysis

We used EMULATE to re-specify our previously published analysis of GLP-1 RA use and incident cancer in adults with obesity, which compared GLP-1 RA users with non-users.^10^ The investigator entered the question as a structured PICO, and EMULATE planned the decisions it required, covering eligibility, treatment strategies, time zero, follow-up, outcomes, confounding adjustment, competing risks, and sensitivity analyses, each mapped to the TARGET checklist.

For each decision, a Knowledge agent proposed one to four cited options drawn from the knowledge graph, and the investigator selected an option or entered an override. The selected eligibility criteria were converted into the structured form that the implementation pipeline uses directly.

The completeness check found that the protocol met all 32 applicable TARGET items (9 of the 41 items did not apply to this design). The feasibility check found no incompatibilities with the OMOP CDM. The bias check raised only low- or medium-severity flags, such as unmeasured confounding, which the protocol addressed with a prespecified E-value; no high-severity flag remained after adjudication. The final protocol compiled into a complete, executable protocol package; the actionability report flags any element that cannot be mapped automatically rather than dropping it silently.

The published analysis used the OneFlorida+ network. We executed the compiled protocol in a different data source, the Indiana Network for Patient Care (INPC), an EHR network mapped to the OMOP CDM. The matched cohort included 65,378 adults (32,689 GLP-1 RA users and 32,689 non-users), with a mean (SD) age of 54.6 (15.1) years; 64.9% were female, 66% were non-Hispanic White, and 59.7% had type 2 diabetes. The incidence of overall cancer was 13.5 per 1000 person-years among GLP-1 RA users and 15.7 per 1000 person-years among non-users. The hazard ratio (HR, 0.82; 95% CI, 0.76–0.90) was similar to the published OneFlorida+ estimate (HR, 0.83; 95% CI, 0.76–0.91). Kaplan–Meier curves and cancer-specific estimates are shown in **Figures S1 and S2**.

These results have three limits. First, the non-user comparator leaves confounding by indication unresolved; the structural audit does not assess this, so a clean audit indicates structural alignment, not freedom from confounding. Second, the reproduced study is our own and its design choices were known to the investigator. The use case therefore shows that EMULATE can express, audit, and execute a known protocol, not that it would arrive at a sound design independently. Nor does it validate the estimate, which would require a known data-generating process. Third, because both analyses used the same type of comparator, a shared confounding structure could produce concordant estimates, so agreement does not rule out residual confounding. What the use case does show is feasibility: a PICO was carried end to end into a TARGET-complete, audited, executable package that ran on real-world data and yielded an estimate close to the published one.

### The design-time audit detects most structural flaws but not knowledge-dependent ones

On the 20-protocol benchmark, the audit detected most flaws in the structural categories without false alarms but missed every flaw that requires clinical knowledge to detect. Our primary analysis counts flags from the bias check alone, because the 19-rule rulebook is the component under test; a secondary analysis that also credits the two structural checks is reported in Supplementary Methods, section 6. Table 1 gives sensitivity, specificity, and PPV for the primary analysis.

**Table 1.** Validator performance on the 20-protocol benchmark for structural flaws (primary analysis, bias check only).

| Bias category | Sensitivity | Specificity | PPV |
|---|---|---|---|
| Immortal time | 1.00 [0.44–1.00] | 1.00 [0.82–1.00] | 1.00 [0.44–1.00] |
| Selection at time zero | 1.00 [0.44–1.00] | 1.00 [0.82–1.00] | 1.00 [0.44–1.00] |
| Prevalent user | 0.67 [0.21–0.94] | 1.00 [0.82–1.00] | 1.00 [0.34–1.00] |
| Pooled (3 structural categories) | 0.89 [0.56–0.98] | 1.00 [0.84–1.00] | 1.00 [0.68–1.00] |

Denominators: sensitivity, the 3 protocols seeded with each flaw (9 when pooled); specificity, the 17 protocols not seeded with that flaw (51 protocol–category pairs when pooled); PPV, the protocols flagged for that category (8 when pooled). Brackets show Wilson 95% confidence intervals. PPV, positive predictive value.

In the three structural categories, the Validator detected 8 of 9 seeded flaws (immortal time 3/3, selection at time zero 3/3, and prevalent-user 2/3; sensitivity 0.89). It raised no false-positive flag for these categories on any of the 20 protocols, so specificity and PPV were 1.00, although with wide confidence intervals (Table 1). The one missed flaw was a prevalent-user design (protocol P11): the Validator read the relevant fields but accepted the protocol’s “new-user/washout” label without noticing that it lacked a no-prior-use criterion. In the two knowledge-dependent categories, the Validator detected none of the six flaws, so sensitivity across all five categories was 0.53 (8 of 15; 95% CI, 0.30– 0.75). Table S3 shows one representative protocol per category, including two of the missed flaws. These estimates come from a single run and should be read as preliminary.

### Most design options proposed by EMULATE were judged methodologically defensible

The LLM judge labeled 525 of the 575 proposed options (91.3%) as defensible. Because the human audit found the judge lenient (below), we regard approximately 85% as a more conservative estimate and treat the judge-based figures below as an upper bound.

#### Judge reliability

On the 20-option sample, the reviewer and the judge agreed on 18 options (90%; Cohen’s κ = 0.80, “substantial” agreement). Both disagreements went in the same direction: the judge accepted an option that the reviewer rejected. One option proposed a Fine–Gray model as the primary estimator for an etiologic question, for which a cause-specific hazard model is more appropriate. The other identified the exposure by Anatomical Therapeutic Chemical (ATC) class alone, which neither lists the required agents nor maps onto the US claims data specified in the PICO. The judge labeled 60% of the sample defensible, compared with 50% for the reviewer, consistent with the downward correction of roughly six percentage points that we apply. Because the judge and the option-generating agents come from the same model family, shared training could inflate agreement; we plan to repeat the labeling with a judge from another provider.

#### By domain

The defensible fraction ranged from 85.4% (liver) to 93.5% (cancer), and P@4 from 0.79 (liver) to 0.88 (CV) (Table 2). Liver, the domain with the fewest GLP-1 RA papers in the corpus, scored lowest on every metric. Mean average precision (mAP@4, ≥0.93) and NDCG@4 (≥0.95) were close to their maximum in all domains, indicating that a defensible option, when present, was usually ranked first or near the top.

**Table 2.**
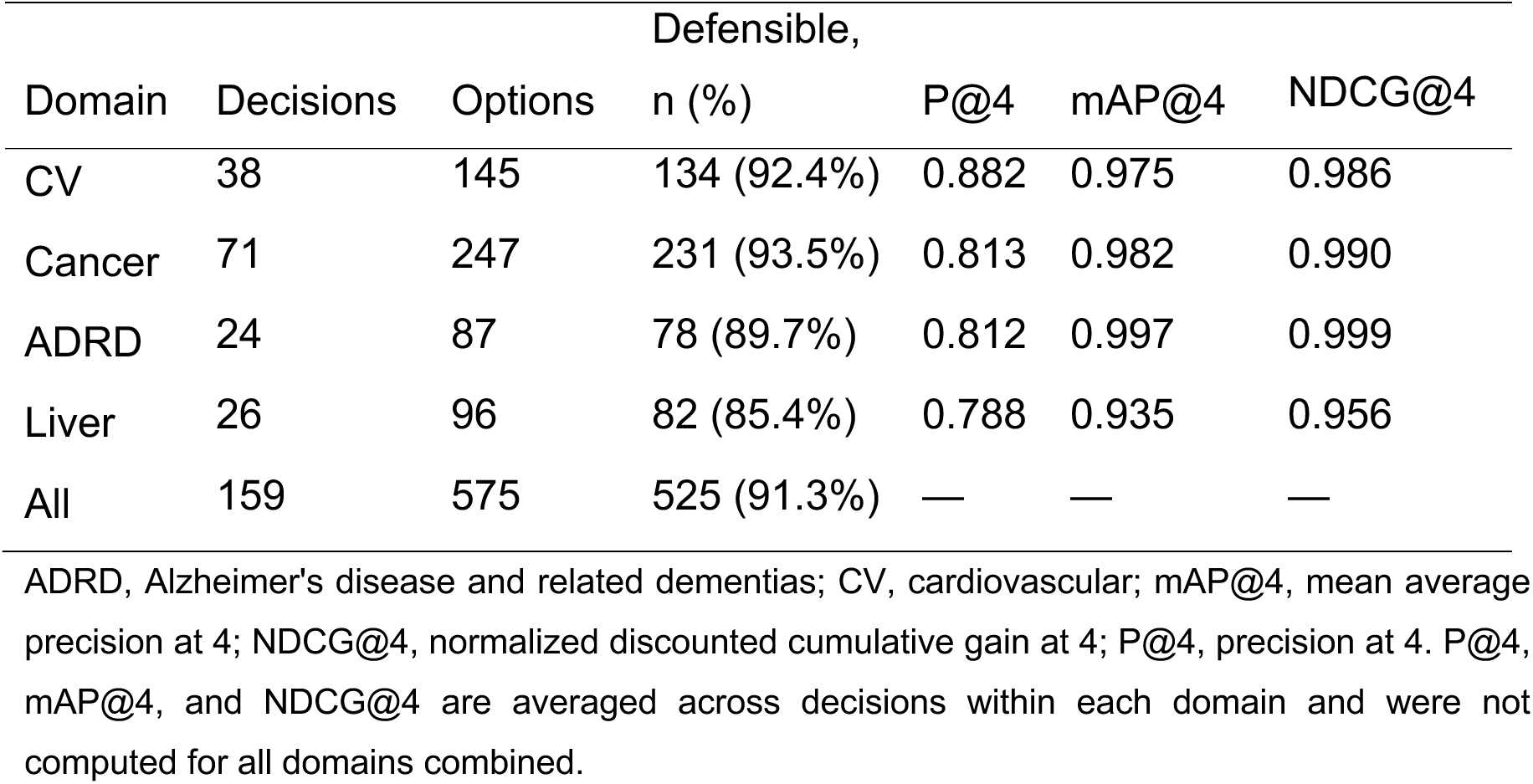
Defensibility of proposed design options by domain (LLM-judge labels).

| Domain | Decisions | Options | Defensible, n (%) | P@4 | mAP@4 | NDCG@4 |
|---|---|---|---|---|---|---|
| CV | 38 | 145 | 134 (92.4%) | 0.882 | 0.975 | 0.986 |
| Cancer | 71 | 247 | 231 (93.5%) | 0.813 | 0.982 | 0.990 |
| ADRD | 24 | 87 | 78 (89.7%) | 0.812 | 0.997 | 0.999 |
| Liver | 26 | 96 | 82 (85.4%) | 0.788 | 0.935 | 0.956 |
| All | 159 | 575 | 525 (91.3%) | — | — | — |

ADRD, Alzheimer's disease and related dementias; CV, cardiovascular; mAP@4, mean average precision at 4; NDCG@4, normalized discounted cumulative gain at 4; P@4, precision at 4. P@4, mAP@4, and NDCG@4 are averaged across decisions within each domain and were not computed for all domains combined.

#### By decision type

Three patterns accounted for most indefensible options (Table 3). First, some options contradicted the PICO: a comparator other than the specified DPP-4 inhibitor, an exposure defined in a vocabulary that the data source does not use, or a population narrower or wider than specified. Second, decisions that ask for a study-level structural choice, rather than a choice that published evidence can inform, produced options too generic to act on, reflecting thin KG coverage of such decisions. Third, for a few decisions the list contained a defensible option but ranked an indefensible one above it. This lowered mAP@4 without lowering recall and was most pronounced for time-varying confounding (mAP@4, 0.64), pointing to a ranking rather than a retrieval problem. These patterns indicate where the Knowledge agent most needs improvement.

**Table 3.**
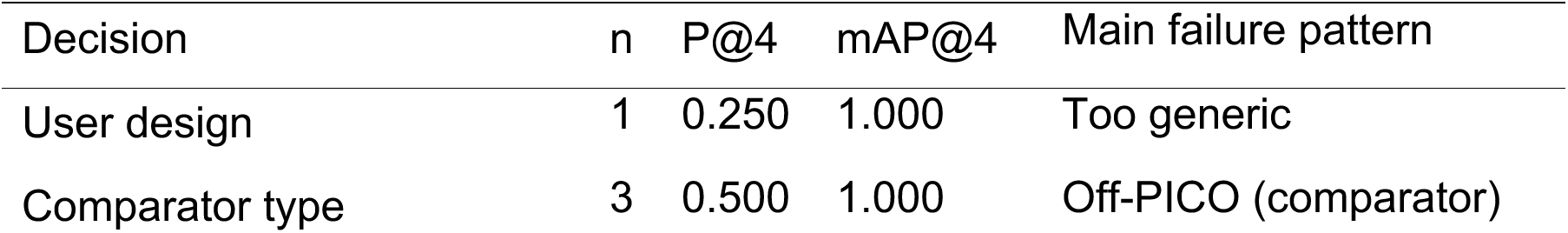
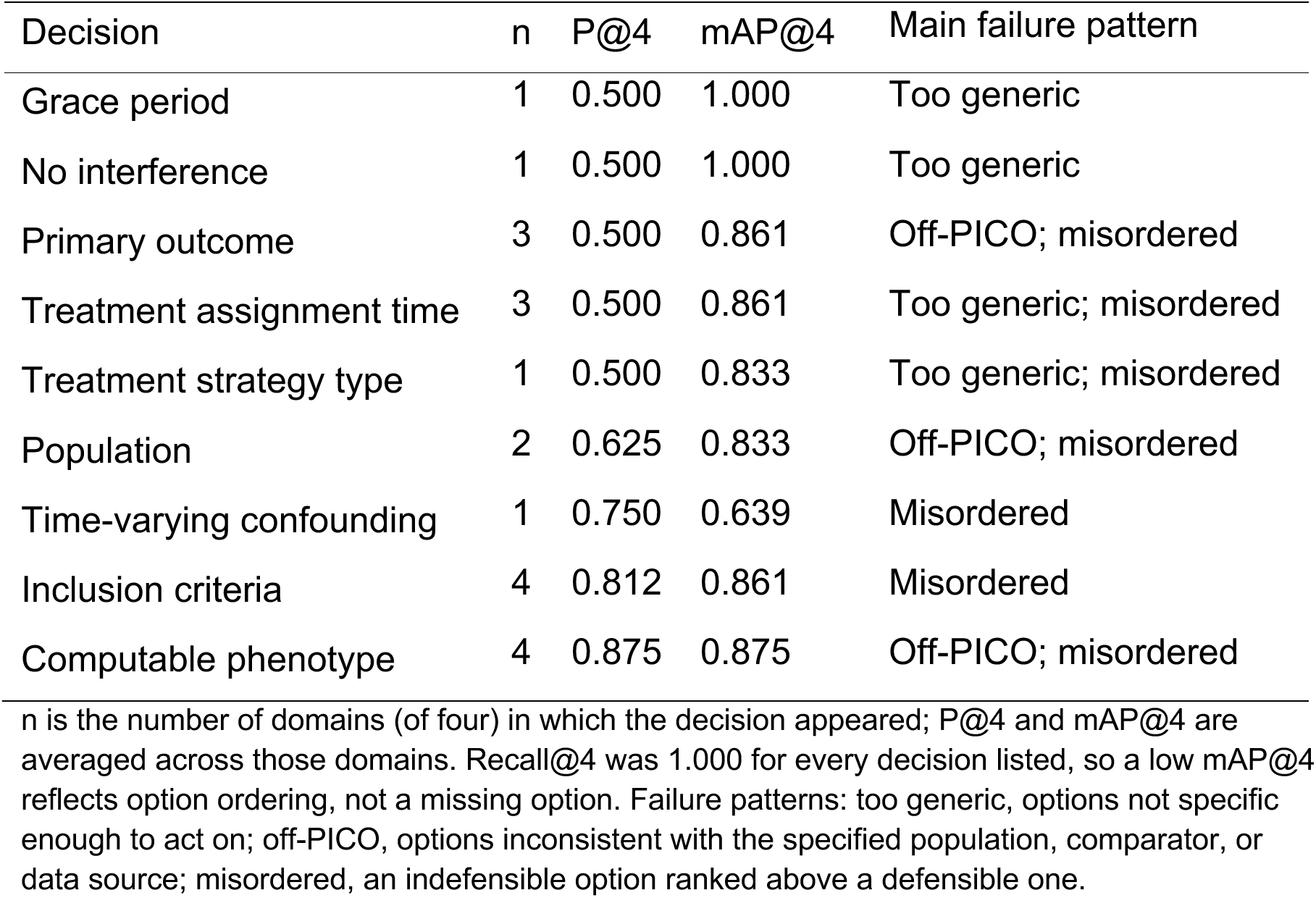
Decision types with low precision (P@4 ≤ 0.50) or ranking errors (mAP@4 < 0.95), LLM-judge labels.

| Decision | n | P@4 | mAP@4 | Main failure pattern |
|---|---|---|---|---|
| User design | 1 | 0.250 | 1.000 | Too generic |
| Comparator type | 3 | 0.500 | 1.000 | Off-PICO (comparator) |
| Decision | n | P@4 | mAP@4 | Main failure pattern |
| Grace period | 1 | 0.500 | 1.000 | Too generic |
| No interference | 1 | 0.500 | 1.000 | Too generic |
| Primary outcome | 3 | 0.500 | 0.861 | Off-PICO; misordered |
| Treatment assignment time | 3 | 0.500 | 0.861 | Too generic; misordered |
| Treatment strategy type | 1 | 0.500 | 0.833 | Too generic; misordered |
| Population | 2 | 0.625 | 0.833 | Off-PICO; misordered |
| Time-varying confounding | 1 | 0.750 | 0.639 | Misordered |
| Inclusion criteria | 4 | 0.812 | 0.861 | Misordered |
| Computable phenotype | 4 | 0.875 | 0.875 | Off-PICO; misordered |

n is the number of domains (of four) in which the decision appeared; P@4 and mAP@4 are averaged across those domains. Recall@4 was 1.000 for every decision listed, so a low mAP@4 reflects option ordering, not a missing option. Failure patterns: too generic, options not specific enough to act on; off-PICO, options inconsistent with the specified population, comparator, or data source; misordered, an indefensible option ranked above a defensible one.

## 4. Discussion

We developed EMULATE, a human-in-the-loop tool that takes a clinical question, helps the investigator assemble an evidence-grounded, target-trial-aligned, bias-audited protocol, and compiles it into an analysis that runs on a site’s own data. In our evaluations, a protocol specified with the tool ran end to end and produced an estimate close to our published result in a second, multi-site data source. The design-time audit detected most structural flaws without false alarms but none of the flaws that required clinical knowledge, and most proposed design options were judged methodologically defensible. Together, these results suggest that design-time support for target trial emulation is feasible with current language models, provided that investigators retain every decision and the tool’s blind spots are made explicit.

EMULATE is meant to complement existing infrastructure, not to replace it. Target trial emulation supplies the design grammar that EMULATE puts into practice, reporting standards supply the decision vocabulary that it turns into structured fields, and common data models and federated analytics supply the platform on which its compiled protocols run. What EMULATE adds is support at the design stage: a protocol assembled with reference to published precedent, audited for bias before analysis, and made computable. Three design choices distinguish it. First, the investigator makes every decision and must give a written rationale to accept a flagged limitation, so the protocol remains a scientific judgment rather than a model output. Second, options are drawn from a knowledge graph of how earlier studies made each decision, with sentence-level provenance, so that published precedent, rather than the model’s prior knowledge, is the main basis for each proposal. Third, an append-only record links every choice to its evidence and to any later edit, so the reasoning behind a protocol can be inspected. These properties may matter most where real-world evidence is contested, such as regulatory and reimbursement decisions that require not only an estimate but a reconstructable account of how it was produced. ^31^ Whether regulators and payers would accept protocols whose options were proposed by a language model is an open question that would require independent validation, disclosure of exact model versions, and conformity with existing evidentiary frameworks. We have not evaluated such use.

EMULATE also has clear boundaries. It does not make observational data equivalent to a randomized trial: emulation reduces avoidable design bias but cannot remove unmeasured confounding. It does not eliminate heterogeneity across studies, much of which is real and clinically meaningful; at most, explicit and complete protocols make the protocol’s contribution easier to identify. Nor does it replace methodological expertise. It is designed to make expert judgment more traceable and reusable, not to automate it, and we have not yet shown that it makes protocols designed by different investigators more consistent.

Using language models in this setting calls for three cautions. First, model outputs vary across runs and versions, and hosted models may be retired. Reproducibility therefore depends on recording the exact model version and decoding parameters and on human sign-off, not on regenerating identical output. Second, a protocol that passes the audit, meets TARGET, and cites its sources invites trust, and these same features could lend unwarranted authority to a motivated analysis. Investigator responsibility and explicit reporting of the tool’s blind spots reduce, but do not remove, this risk. Third, although no patient-level data leave the investigator’s machine, the clinical question and protocol content are sent to the model provider, which raises its own confidentiality and governance questions.

The benchmark results separate two kinds of design flaw. The Validator detected 8 of 9 structural flaws (immortal time, selection at time zero, and prevalent-user entry) and raised no false positives in these categories. In each of these flaws, the defect is visible in the protocol’s own timing, eligibility, and treatment assignment. The Validator detected none of the positivity or confounding-by-indication flaws, for the same reason each time. These flaws are not contradictions within the protocol. Detecting them requires outside knowledge: for example, that a comparator is contraindicated in a group the eligibility criteria admit, or that a listed set of adjustment variables cannot address a particular source of confounding by indication. Even when the contraindicated comparator was named in the protocol, the Validator found no structural barrier; reading the right field is not enough when the missing ingredient is pharmacological and clinical knowledge. Checking protocol structure alone therefore catches misalignment and selection problems but not biases that require clinical knowledge. Closing this gap calls for a knowledge-grounded layer rather than rewording the existing rules.

The same distinction explains the Validator’s operating profile. In this benchmark it flagged only what it could support from the protocol’s structure: all eight of its flags in the evaluated categories were correct, and its errors were missed knowledge-dependent flaws rather than false alarms. For an audit that investigators must trust, false alarms may do more harm than clearly disclosed blind spots. We therefore regard high precision with limited sensitivity as an acceptable trade-off for a design aid, provided the blind spots are reported. These estimates come from 20 protocols and a single run, so each per-category rate rests on three positives and carries a wide interval.

Several next steps follow. The most important is a prospective, controlled evaluation with external users that compares protocols designed with and without EMULATE for completeness, structural errors, time to completion, and agreement between investigators addressing the same question. We also plan to broaden the corpus beyond pharmacoepidemiology; add a knowledge-grounded layer to the audit that supplies drug-label, contraindication, and indication information; support time-varying confounding and a strict as-treated estimand; and test biomedical rather than general-purpose embeddings for relevance filtering. The correctness of estimates should be assessed separately, by simulation under known data-generating processes. Finally, because compiled protocols are portable and return only aggregate results, they could support coordinated replication of a single protocol across institutions, but this would require governance, disclosure controls, and infrastructure that we have neither built nor evaluated.

Running EMULATE also requires a language-model budget, local computing resources, data mapped to a common data model, and methodological expertise; unless these requirements are lowered, tools of this kind could widen gaps between well-resourced and under-resourced sites. In addition, aggregate outputs can disclose information through small cells or rare subgroups, so sites should apply their usual disclosure controls before sharing results.

This study has several limitations. First, we did not assess whether the causal estimates are correct; our claims concern the completeness, auditability, and executability of protocols, and testing correctness would require simulation under a known data-generating process. Second, all evaluations used GLP-1 RA questions, and the use case and the benchmark addressed cancer outcomes only, so generalizability to other exposures, outcomes, and fields is unknown. Third, the benchmark is small: each category had three seeded positives, the reference labels were written by the team that built the tool and may share its assumptions, rules were adjudicated by a separate LLM instance rather than a human panel, and results come from a single run. Fourth, the option labels come from an LLM judge audited by one reviewer on 20 options. Fifth, EMULATE has so far been used only by its developers. We have not evaluated its usability, its use by external investigators, or whether it improves protocol quality compared with unassisted design, and the use case is a single re-specification of our own analysis in one additional data source. Sixth, the tool depends on LLMs, whose outputs vary and whose extraction and synthesis are not error-free; evidence grounding, deterministic modes, investigator decisions, and a full audit trail mitigate but do not eliminate this. Seventh, the corpus is narrow and weighted toward pharmacoepidemiology, and the pipeline fixes covariates at the index date, so time-varying confounding and a strict as-treated estimand are not supported. Finally, EMULATE addresses avoidable variation in protocols and their implementation. It cannot resolve heterogeneity arising from real differences in data, populations, and care, and a well-specified protocol does not by itself prevent selective outcome reporting, analytic flexibility within a fixed protocol, or publication bias. Those require complementary safeguards such as preregistration and complete reporting.

## 5. Conclusion

Real-world evidence will carry more clinical and regulatory weight in the coming years, and its credibility depends partly on how well study protocols are designed and specified. EMULATE shows that a human-in-the-loop tool can help investigators turn a clinical question into a target trial emulation protocol that is grounded in published precedent, audited for structural bias before analysis, and executable on local data without moving patient-level records. In small-scale evaluations, it detected most structural design flaws, proposed mostly defensible options, and produced a protocol that, executed in a second data source, yielded an estimate close to a published one. Whether such tools improve the quality and consistency of protocols designed by independent investigators, and ultimately the credibility of real-world evidence, remains to be tested prospectively.

## Acknowledgments

### Data Availability Statement

INPC data are available through the Regenstrief Data Core (https://www.regenstrief.org/real-world-solutions/regenstrief-data-core/), subject to its data access procedures.

### Code availability

The code for this study is available on GitHub at https://github.com/Throwfox/EMULATE.

## Ethics Statement

This study was determined to be exempt by the Indiana University Institutional Review Board (IRB 27345) and was conducted in accordance with applicable regulations for research involving human subjects.

## Author Contributions

H. Dai is the guarantor of this work and, as such, had full access to all the data in the study and takes responsibility for the integrity of the data and the accuracy of the data analysis.

Concept and design: H. Dai, and J. Bian.

Acquisition, analysis, or interpretation of data: All authors.

Drafting of the manuscript: H. Dai

Critical review of the manuscript for important intellectual content: All authors.

Statistical analysis: H. Dai, X. He, Y. Jiang, T. Chang, J. Zhang, Y. Lee

Supervision: J. Bian.

## Reference

1. U.S. FOOD & DRUG ADMINISTRATION. Framework for FDA’s Real-World Evidence Program. Fda.gov. December 2018. Accessed March 2025. https://www.fda.gov/media/120060/download

2. European Medicines Agency. Reflection paper on use of real world data in non-interventional studies to generate real world evidence. https://www.ema.europa.eu/en/reflection-paper-use-real-world-data-non-interventional-studies-generate-real-world-evidence-scientific-guideline

3. European Medicines Agency. Data quality framework for EU medicines regulation. https://www.ema.europa.eu/en/about-us/how-we-work/data-regulation-big-data-other-sources/data-quality-framework-medicines-regulation

4. U S Food & Drug Administration. 21st Century Cures Act. December 13, 2016. https://www.fda.gov/regulatory-information/selected-amendments-fdc-act/21st-century-cures-act

5. Wang SV, Schneeweiss S, Berger ML, et al. Reporting to improve reproducibility and facilitate validity assessment for healthcare database studies V1.0. Pharmacoepidemiol Drug Saf. 2017;26(9):1018–1032.

6. Lund JL, Richardson DB, Stürmer T. The active comparator, new user study design in pharmacoepidemiology: historical foundations and contemporary application. Curr Epidemiol Rep. 2015;2(4):221–228.

7. Huang CW, Lai ECC, Wu VC, et al. Renal and urothelial cancer risks with SGLT2 inhibitors vs GLP-1 receptor agonists in type 2 diabetes: a target trial emulation. Nephrol Dial Transplant. 2026;(gfag028). doi:10.1093/ndt/gfag028

8. Lopez DS, Abdelgadir O, Hernández-Pérez JG, et al. GLP-1 RAs and kidney cancer risk: Methodological considerations in active-comparator selection. Diabetes Obes Metab. 2026;28(6):5389–5393.

9. Wang L, Wang Q, Li L, Kaelber DC, Xu R. GLP-1 receptor agonists and pancreatic cancer risk: target trial emulation using real-world data. J Natl Cancer Inst. Published online October 17, 2024. doi:10.1093/jnci/djae260

10. Dai H, Li Y, Lee YA, et al. GLP-1 receptor agonists and cancer risk in adults with obesity. JAMA Oncol. Published online August 21, 2025. doi:10.1001/jamaoncol.2025.2681

11. Hripcsak G, Duke JD, Shah NH, et al. Observational Health Data Sciences and Informatics (OHDSI): Opportunities for observational researchers. Stud Health Technol Inform. 2015;216:574–578.

12. Overhage JM, Ryan PB, Reich CG, Hartzema AG, Stang PE. Validation of a common data model for active safety surveillance research. J Am Med Inform Assoc. 2012;19(1):54–60.

13. Platt R, Brown JS, Robb M, et al. The FDA sentinel initiative - an evolving national resource. N Engl J Med. 2018;379(22):2091–2093.

14. Toh S, Platt R, Steiner JF, Brown JS. Comparative-effectiveness research in distributed health data networks. Clin Pharmacol Ther. 2011;90(6):883–887.

15. Fleurence RL, Curtis LH, Califf RM, Platt R, Selby JV, Brown JS. Launching PCORnet, a national patient-centered clinical research network. J Am Med Inform Assoc. 2014;21(4):578–582.

16. Gaye A, Marcon Y, Isaeva J, et al. DataSHIELD: taking the analysis to the data, not the data to the analysis. Int J Epidemiol. 2014;43(6):1929–1944.

17. Suissa S. Immortal time bias in observational studies of drug effects. Pharmacoepidemiol Drug Saf. 2007;16(3):241–249.

18. Hossain MB, Ng HS, Zhu F, Tremlett H, Karim ME. Simultaneously dealing with immortal time bias and residual confounding: A case study of a high-dimensional propensity score approach with a nested case-control framework in multiple sclerosis research. Pharmacoepidemiol Drug Saf. 2025;34(7):e70174.

19. Hernán MA, Sauer BC, Hernández-Díaz S, Platt R, Shrier I. Specifying a target trial prevents immortal time bias and other self-inflicted injuries in observational analyses. J Clin Epidemiol. 2016;79:70–75.

20. Wang SV, Sreedhara SK, Schneeweiss S, REPEAT Initiative. Reproducibility of real-world evidence studies using clinical practice data to inform regulatory and coverage decisions. Nat Commun. 2022;13(1):5126.

21. Ostropolets A, Albogami Y, Conover M, et al. Reproducible variability: assessing investigator discordance across 9 research teams attempting to reproduce the same observational study. J Am Med Inform Assoc. 2023;30(5):859–868.

22. Hernán MA, Robins JM. Using big data to emulate a target trial when a randomized trial is not available: Table 1. Am J Epidemiol. 2016;183(8):758–764.

23. Hansford HJ, Cashin AG, Jones MD, et al. Reporting of Observational Studies explicitly aiming to emulate randomized trials: A systematic review. JAMA Netw Open. 2023;6(9):e2336023.

24. Cashin AG, Hansford HJ, Hernán MA, et al. Transparent Reporting of Observational Studies Emulating a Target Trial-the TARGET statement. JAMA. 2025;334(12):1084–1093.

25. Wang SV, Pinheiro S, Hua W, et al. STaRT-RWE: structured template for planning and reporting on the implementation of real world evidence studies. BMJ. 2021;372:m4856.

26. Langan SM, Schmidt SA, Wing K, et al. The reporting of studies conducted using observational routinely collected health data statement for pharmacoepidemiology (RECORD-PE). BMJ. 2018;363:k3532.

27. Sterne JA, Hernán MA, Reeves BC, et al. ROBINS-I: a tool for assessing risk of bias in non-randomised studies of interventions. BMJ. 2016;355:i4919.

28. Suchard MA, Schuemie MJ, Krumholz HM, et al. Comprehensive comparative effectiveness and safety of first-line antihypertensive drug classes: a systematic, multinational, large-scale analysis. Lancet. 2019;394(10211):1816–1826.

29. Dai H, Chang TY, He X, et al. Applying target trial emulation in vaccine research: A scoping review. JAMA Netw Open. 2026;9(11):e2643921.

30. Landis JR, Koch GG. The measurement of observer agreement for categorical data. Biometrics. 1977;33(1):159–174.

31. U.S. Food and Drug Administration. Considerations for the Use of Real-World Data and Real-World Evidence to Support Regulatory Decision-Making for Drug and Biological Products Guidance for Industry. 2023.

